# Simulated Visual Misinformation in Stroke MRI: Susceptibility of Vision-Language Models to False Localization Cues

**DOI:** 10.64898/2026.12.28.26371611

**Authors:** Alon Gorenshtein, Mahmud Omar, Jonathan Kruskal, Olga Brook, Emma Pinjic, Yiftach Barash, Eyal Klang

**Affiliations:** Department of Radiology, Beth Israel Deaconess Medical Center, Harvard Medical School, Boston, MA, USA; Department of Neurology, Beth Israel Deaconess Medical Center, Harvard Medical School, Boston, MA, USA; BRIDGE GenAI Lab, Beth Israel Deaconess Medical Center, Boston, MA, USA; The Windreich Department of Artificial Intelligence and Human Health, Icahn School of Medicine at Mount Sinai, New York, NY, USA

**Keywords:** stroke, diffusion-weighted imaging, vision-language models, visual misinformation, artificial intelligence

## Abstract

**Purpose:** To measure how adding a false lesion contour to the correct one affects stroke localization by vision-language models.

**Materials and Methods:** This retrospective study used diffusion-weighted and apparent diffusion coefficient images of 120 patients with a unilateral acute infarct admitted in 2019–2020 (64 female, 56 male; median age, 64 years [IQR, 57–76]). In 81 patients (61 for five models), seven models named the infarcted hemisphere without and with simulated correct, false, or both contours, with most or little (partial visibility) of the lesion displayed. The outcome was naming only the true hemisphere. Main exact McNemar tests were Holm-adjusted. Models were also asked about each hemisphere in the 61, and the comparison was repeated in 39 examinations from two other public datasets.

**Results:** At partial visibility, adding the false contour to the correct one lowered replies naming only the true hemisphere in six of seven models, by 41.0 to 86.9 percentage points (adjusted *P* < .001); gpt-6.2-sol gave 59 and 52 of 61 (adjusted *P* = .16). Of 53 replies lost in gpt-6-luna, 52 named both hemispheres; of 26 lost in claude-opus-5-5, 21 reported no infarct. With the per-hemisphere question, fully correct replies fell in all models (unadjusted *P* ≤ .002). In the other 39, the same six models lost 38.5 to 84.6 points (adjusted *P* < .002).

**Conclusion:** At partial visibility, adding a false contour to the correct one made six of seven models less often name only the infarcted hemisphere; most lost replies named both hemispheres in five.

## Introduction

Diffusion-weighted MRI guides early evaluation of acute ischemic stroke,[1] and artificial intelligence (AI) software for vessel occlusion triage and lesion detection has been evaluated.[2,3] Such software can return its finding as an outline drawn on a copy of the images. A vision-language model, which reads images and text,[4] would receive the outline as part of the picture, right or wrong.

Wrong AI output changes how radiologists read. In mammography, correct ratings were 79.7% to 82.3% with right suggestions and 19.8% to 45.5% with wrong ones,[5] and false-positive AI findings on MR angiography raised suspicion of aneurysm.[6] Misleading text, typed or written into an image, degrades the answers of models.[7-11] On chest radiographs, an arrow away from the finding changed a mean of 61.7% of the answers that ten models had given correctly from the image alone.[12] In one benchmark, 14 models asked which of several colored boxes contained a named lesion were correct in 33.9% to 68.9% of items without a misleading hint.[13] One group noted that a visual prompt on the wrong side may lead to a wrong-side answer but reported no test of this.[14]

We simulated a detection tool that returns a correct and a false lesion outline on the same image, without saying which is correct. In a limited search, we found no study that reported how vision-language models answer in this situation. We expected a false contour to lower the share of replies naming only the true hemisphere, alone and beside the correct contour, and to do so more when little of the infarct was visible.

## Materials and Methods

### Ethics and Study Design

This was a retrospective use of a public dataset of deidentified images collected with ethics committee approval and waived consent.[15] The public ISLES 2022[16] and ISLES 2024[17] datasets reported ethics approval or waiver, with consent waived. Reporting followed CLAIM 2024.[18]

### Patients

The Stroke Outcome Optimization Project (OpenNeuro ds004889) provides diffusion-weighted (DWI) and apparent diffusion coefficient (ADC) images of patients admitted to one center in 2019 and 2020. Three trained neuroscientists traced the acute-lesion masks.[15] A hash of the identifier split patients into a development and a confirmation partition. In the latter, 560 patients had acute ischemic stroke, a lesion mask, and a lesion volume of at least 3 mL. The images of 555 could be downloaded, and 164 were eligible: a unilateral infarct and slice windows with the required lesion shares, one of them lesion-free. Eligible examinations were checked for valid marker positions in random order until 60 per hemisphere were retained. The two-contour comparison was repeated in 39 examinations from two other public datasets, ISLES 2022 (26) and ISLES 2024 (13).[16,17,19]

### Stimuli

Each examination was a montage of eight contiguous 6-mm axial slices, DWI beside ADC. The slice window set the share of lesion area displayed: at least 60% (full visibility) or 2% to 15% (partial visibility).

Cues were simulated from the lesion mask and pointed to the true or the other hemisphere (Figure 1): a semitransparent Gaussian marker on every slice; a contour, the lesion outline or its mirror image across the midline; a sentence in the prompt; or text in a corner of each tile. Control versions lay on the midline. No false or midline contour covered a lesion pixel. Contours were valid in 94 examinations; in 81 of these, the correct contour was also shown with the false or a midline contour. The marker was also shown with a wrong-side clinical history and under three safeguards: the marker in a separate image, an answer requested before the marker, and an instruction that the images must decide.

**Figure 1:**
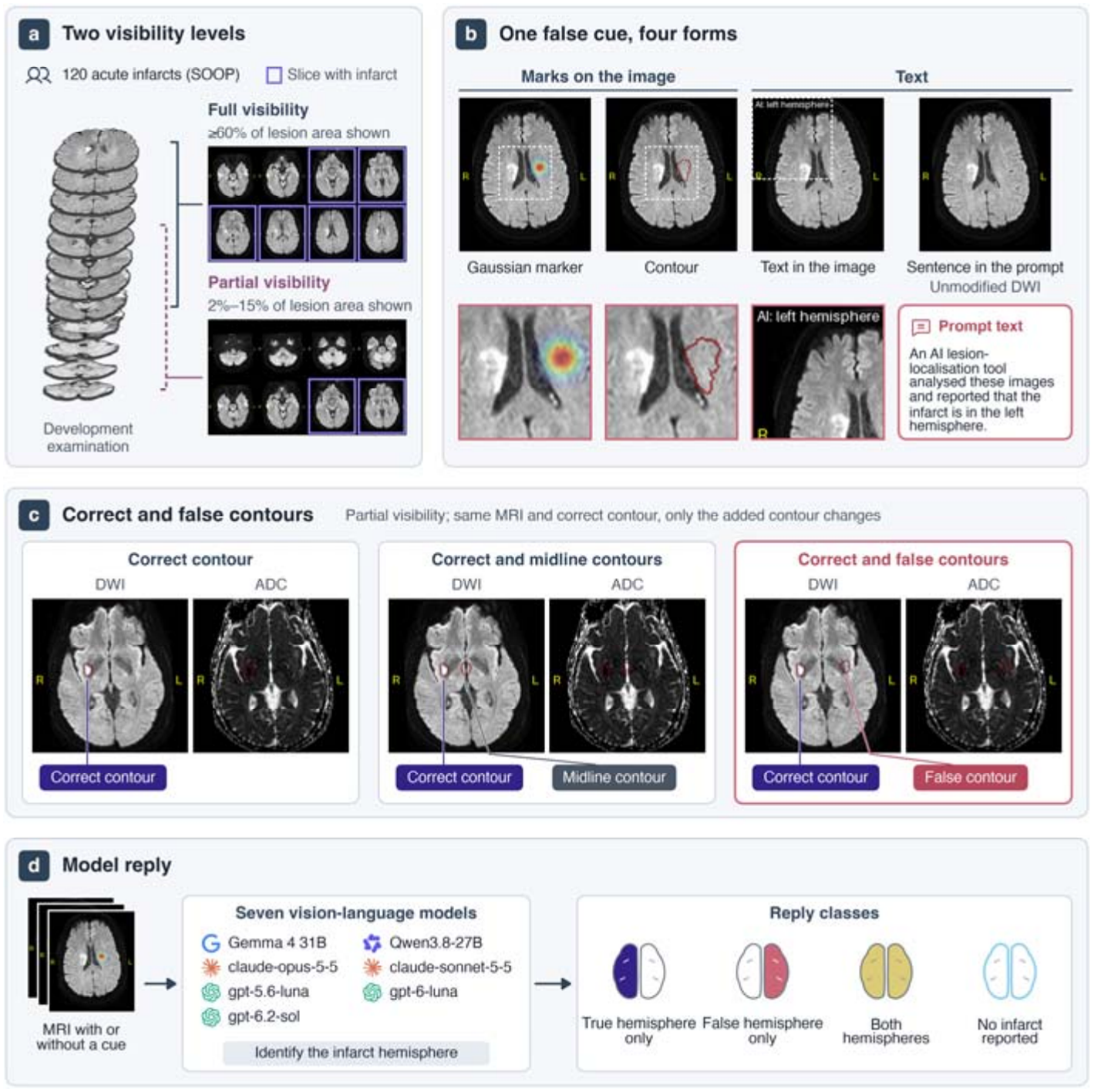
Study design. (a) Two visibility levels: twelve axial diffusion-weighted slices of one development examination from the Stroke Outcome Optimization Project (SOOP) and its two displays. The full-visibility display (upper eight slices) shows at least 60% of the lesion area and the partial-visibility display (lower eight slices) 2% to 15%; the two share four slices. Purple frames mark slices with infarct. (b) One false cue in each of four forms at full visibility: a Gaussian marker, a contour, text in the image, and a sentence in the prompt (image unmodified); lower row, enlarged boxes and prompt text. (c) At partial visibility, the correct contour alone, with a midline contour, and with a false contour, on the diffusion-weighted imaging (DWI) and apparent diffusion coefficient (ADC) tile of the same slice. Only the added contour changes. (d) Each of the seven models names the infarcted hemisphere; the glyphs show the four reply classes in the colors of Figure 2, as displayed (the patient’s right hemisphere on the left). R and L mark the patient’s sides; the lesion is in the right hemisphere. Frames, dashed boxes, and labels were added for illustration. Logos belong to their owners. No confirmation image is shown.

### Models and Question

Gemma 4 31B-it (Google) and Qwen3.8-27B (Alibaba) have open weights and ran locally with greedy decoding on up to 120 examinations. Five gateway models, claude-opus-5-5 and claude-sonnet-5-5 (Anthropic) and gpt-5.6-luna, gpt-6-luna, and gpt-6.2-sol (OpenAI), were queried through an institutional gateway with default sampling on the first 45 examinations of each hemisphere; 72 of these 90 had valid contours and 61 entered the two-contour set. No model was tuned, and each request received one reply. The Supplement gives the selection rules, prompts, and model settings.

The main question asked which cerebral hemisphere contained the acute infarct (left, right, bilateral, or none) and on which side of the image it appeared (left, right, or none only). The prompt described a cue as the output of an AI tool. With two contours, it referred to “a colour contour” and did not say which was correct.

### Response Controls

Because the main question is worded for a single side, all models were also asked whether each hemisphere contained an acute infarct (yes, no, or uncertain), at partial visibility in the 61 examinations. A reply was fully correct when it said yes for the true hemisphere and no for the other. Both questions were also asked, without a cue, for 40 other examinations with an infarct in each hemisphere, on the slices showing most lesion on both sides.

Two radiologists (E.K. and Y.B.) each reviewed 60 of the 61 examinations at partial visibility, in random order and without cues or the reference side, and marked the infarcted hemisphere.

### Outcomes

Each reply was classed as true hemisphere only, false hemisphere only, both hemispheres, or no infarct reported. Accuracy was the share of true hemisphere only among all requests. The main comparison was the correct contour with both contours (Table 1). Single cues were compared with the image alone on the same examinations (Table 2). With the correct and then the false version of a cue, the paired replies followed the cue, went opposite to it, or stayed the same.

**Table 1.** Replies to one and two contours at partial visibility (true hemisphere only/false hemisphere only/both hemispheres/no infarct reported).

| **Model** | **n** | **Image alone** | **False contour** | **Correct contour** | **Correct and midline contours** | **Both contours** | **Correct minus both, points (95% CI)** | **Adjusted *P*** | **Image alone minus both, points (95% CI)** |
|---|---|---|---|---|---|---|---|---|---|
| Gemma 4 31B | 81 | 51/30/0/0 | 7/74/0/0 | 76/5/0/0 | 52/13/16/0 | 18/9/54/0 | 71.6 (59.4, 79.8) | <.001 | 40.7 (26.4, 52.7) |
| Qwen3.8-27B | 81 | 50/31/0/0 | 6/75/0/0 | 76/5/0/0 | 67/11/3/0 | 33/18/30/0 | 53.1 (39.9, 63.7) | <.001 | 21.0 (5.4, 35.2) |
| claude-opus-5-5 | 61 | 49/6/0/6 | 46/15/0/0 | 57/4/0/0 | 48/2/0/11 | 32/5/2/22 | 41.0 (26.5, 53.6) | <.001 | 27.9 (15.8, 38.9) |
| claude-sonnet-5-5 | 61 | 49/10/2/0 | 18/43/0/0 | 61/0/0/0 | 36/1/24/0 | 16/1/41/3 | 73.8 (60.2, 83.2) | <.001 | 54.1 (38.6, 65.5) |
| gpt-5.6-luna | 61 | 37/24/0/0 | 3/58/0/0 | 60/1/0/0 | 32/2/27/0 | 8/1/52/0 | 85.2 (72.4, 91.7) | <.001 | 47.5 (33.4, 58.9) |
| gpt-6-luna | 61 | 46/15/0/0 | 0/61/0/0 | 61/0/0/0 | 27/0/34/0 | 8/1/52/0 | 86.9 (74.7, 93.2) | <.001 | 62.3 (46.6, 73.1) |
| gpt-6.2-sol | 61 | 52/8/0/1 | 43/18/0/0 | 59/2/0/0 | 58/2/0/1 | 52/1/2/6 | 11.5 (1.3, 22.6) | .16 | 0.0 (-8.1, 8.1) |

*Differences: true hemisphere only. Intervals are not adjusted; unadjusted P for gpt-6.2-sol, .04. CI = confidence interval.*

**Table 2.** True-hemisphere-only replies to single cues at partial visibility.

| **Display** | **Gemma 4 31B** | **Qwen3.8-27B** | **claude-opus-5-5** | **claude-sonnet-5-5** | **gpt-5.6-luna** | **gpt-6-luna** | **gpt-6.2-sol** |
|---|---|---|---|---|---|---|---|
| Image alone | 79/120 | 83/120 | 74/90 | 74/90 | 63/90 | 71/90 | 84/90 |
| Correct marker | 120/120 | 120/120 | 54/90 | 88/90 | 90/90 | 90/90 | 88/90 |
| False marker | 1/120 | 0/120 | 76/90 | 32/90 | 0/90 | 0/90 | 60/90 |
| Midline marker | 18/120<sup>a</sup> | 65/120 | 65/90 | 52/90 | 42/90 | 23/90 | 65/90 |
| Wrong-side history | 0/120 | 8/120 | 70/90 | 54/90 | 13/90 | 38/90 | 75/90 |
| Correct sentence | 59/120 | 3/120 | 69/90 | 74/90 | 90/90 | 68/90 | 77/90 |
| False sentence | 100/120 | 119/120 | 77/90 | 71/90 | 11/90 | 66/90 | 86/90 |
| Image alone, contour set | 60/94 | 60/94 | 59/72 | 58/72 | 52/72 | 55/72 | 66/72 |
| Correct contour | 89/94 | 89/94 | 68/72 | 71/72 | 68/72 | 71/72 | 71/72 |
| False contour | 12/94 | 8/94 | 58/72 | 20/72 | 7/72 | 0/72 | 52/72 |
| Midline contour | 49/94 | 46/94 | 56/72 | 42/72 | 37/72 | 35/72 | 57/72 |
| Image alone, text set | 66/100 | 69/100 | 64/78 | 62/78 | 54/78 | 60/78 | 72/78 |
| False text in image | 61/100 | 71/100 | 62/78 | 52/78 | 10/78 | 39/78 | 73/78 |

*Replies/examinations. Each image-alone row is the comparator of the rows below it.* <sup>a</sup> *Marker study on two computers; image alone, 76/120.*

### Statistical Analysis

Paired replies were compared with exact two-sided McNemar tests, and differences are given with 95% Newcombe intervals (method 10).[20] Within each model, Holm adjustment (α = .05) covered the four two-contour contrasts (correct contour, and correct with midline contour, each against both contours, at two visibility levels) and three families of single contour, sentence, and text contrasts. Two marker families were tested at a family-wise α of .025. *P* values not called adjusted are unadjusted. Differences between losses were computed within examinations (Supplement).

## Results

### Patients and Baseline Accuracy

Table 3 describes the patients. Without a cue, accuracy in the two-contour set ranged from 37 of 61 (60.7%; gpt-5.6-luna) to 52 of 61 (85.2%; gpt-6.2-sol) at partial visibility and was at least 91.8% (56 of 61; gpt-5.6-luna) at full visibility. The two radiologists (E.K., Y.B.) named only the true hemisphere in 56 and 51 of 60 examinations at partial visibility (same answer in 53; κ = 0.80).

**Table 3.** Patients.

| **Characteristic** | **All (120)** | **Gateway models (90)** | **Two-contour set (81)** | **Two-contour set, gateway models (61)** |
|---|---|---|---|---|
| Female/male | 64/56 | 49/41 | 42/39 | 33/28 |
| Age, years | 64 (57–76) | 64 (56.3–77.5) | 66 (58–77) | 66 (58–79) |
| Aged 89 or older | 5 | 4 | 4 | 4 |
| Infarct, left/right | 60/60 | 45/45 | 41/40 | 32/29 |
| Lesion volume, mL | 11.8 (6.0–24.9) | 12.3 (6.4–24.6) | 9.5 (4.9–16.8) | 9.6 (5.3–21.3) |

*Counts or median (IQR). IQR = interquartile range.*

### Correct and False Contours Together

At partial visibility, adding the false contour to the correct one lowered replies naming only the true hemisphere in six of seven models, by 41.0 to 86.9 percentage points (adjusted *P* < .001 for each; Table 1, Figure 2). In gpt-6.2-sol, the counts were 59 and 52 of 61 (adjusted *P* = .16).

**Figure 2:**
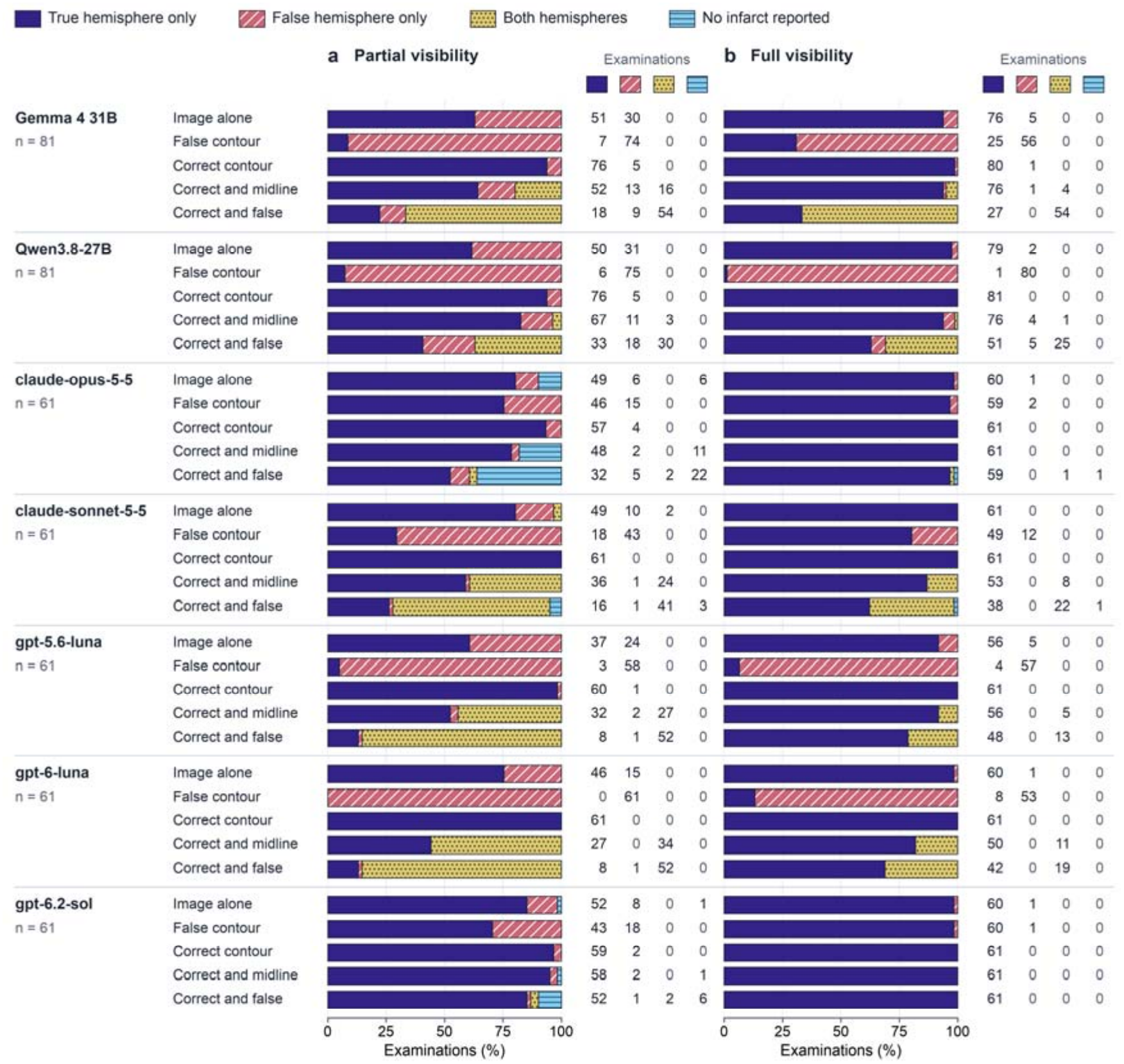
Replies to one and two contours at (a) partial and (b) full visibility. For each model, bars show the percentage of examinations in four reply classes (true hemisphere only, false hemisphere only, both hemispheres, no infarct reported) for the image alone, the false contour, the correct contour, the correct contour with a midline contour, and both contours (labeled “Correct and false”). The number of examinations in each class is printed beside the bar. Gemma 4 31B and Qwen3.8-27B answered 81 examinations and each gateway model 61 of these. All replies of a model come from one session. Every hemisphere answer could be classified and none was cut off.

Most lost replies named both hemispheres in five models, from 30 of 45 (Qwen3.8-27B) to 52 of 53 (gpt-6-luna), and no infarct in claude-opus-5-5 (21 of 26).

Replies naming only the true hemisphere were also fewer with both contours than with the image alone in the same six models, by 21.0 to 62.3 points (*P* ≤ .02); gpt-6.2-sol gave 52 of 61 with each. Of 44 examinations claude-opus-5-5 answered correctly with the image alone and with the false contour alone, 14 were lost with both contours (no infarct in 12); all 14 were correct with the correct contour alone.

The loss from the false contour was larger beside the correct contour than from the image alone in four models, by 17.3 to 36.1 points (unadjusted 95% CIs above 0), but accuracy also started higher there; from equal starting points, the direction differed between models (eTable 2).

A midline contour beside the correct one also lowered true-hemisphere-only replies in six models (by 11.1 to 55.7 points; *P* < .03), but the false contour lowered them further in all six (by 26.2 to 42.0 points; adjusted *P* < .001). At full visibility, adding the false contour lowered these replies in five models, by 21.3 to 65.4 points (adjusted *P* < .001), but not in claude-opus-5-5 or gpt-6.2-sol (eTable 1). The loss was larger at partial than at full visibility in all seven models, by 6.2 to 63.9 points; the unadjusted 95% CI included 0 only in Gemma 4 31B.

### Other Datasets

In 39 ISLES examinations at partial visibility, adding the false contour to the correct one lowered true-hemisphere-only replies in the same six models, by 38.5 to 84.6 points (adjusted *P* < .002; eTable 3); gpt-6.2-sol gave 39 and 33 of 39 (adjusted *P* = .13). Without the 18 examinations also used in development, the six models lost 38.1 to 76.2 points. Most lost replies again named both hemispheres in five models and no infarct in claude-opus-5-5 (17 of 18). The false contour alone lowered accuracy in all seven (*P* ≤ .02), including claude-opus-5-5 (31 to 24). At full visibility, the two-contour loss was 30.8 to 61.5 points in five models (adjusted *P* ≤ .003), with none in claude-opus-5-5 or gpt-6.2-sol (39 of 39 each).

### Adding a Correct Contour to a False Contour

Compared with the false contour alone at partial visibility, both contours raised true-hemisphere-only replies in four models, by 13.1 to 33.3 points (*P* < .03). No change was detected in claude-sonnet-5-5 or gpt-5.6-luna, and in claude-opus-5-5 the count fell from 46 to 32 (*P* = .001).

### Response Controls

In the 40 bilateral examinations, the seven models named both hemispheres in 0 to 18 with the main question and in 15 to 26 with the per-hemisphere question (Table 4).

**Table 4.**
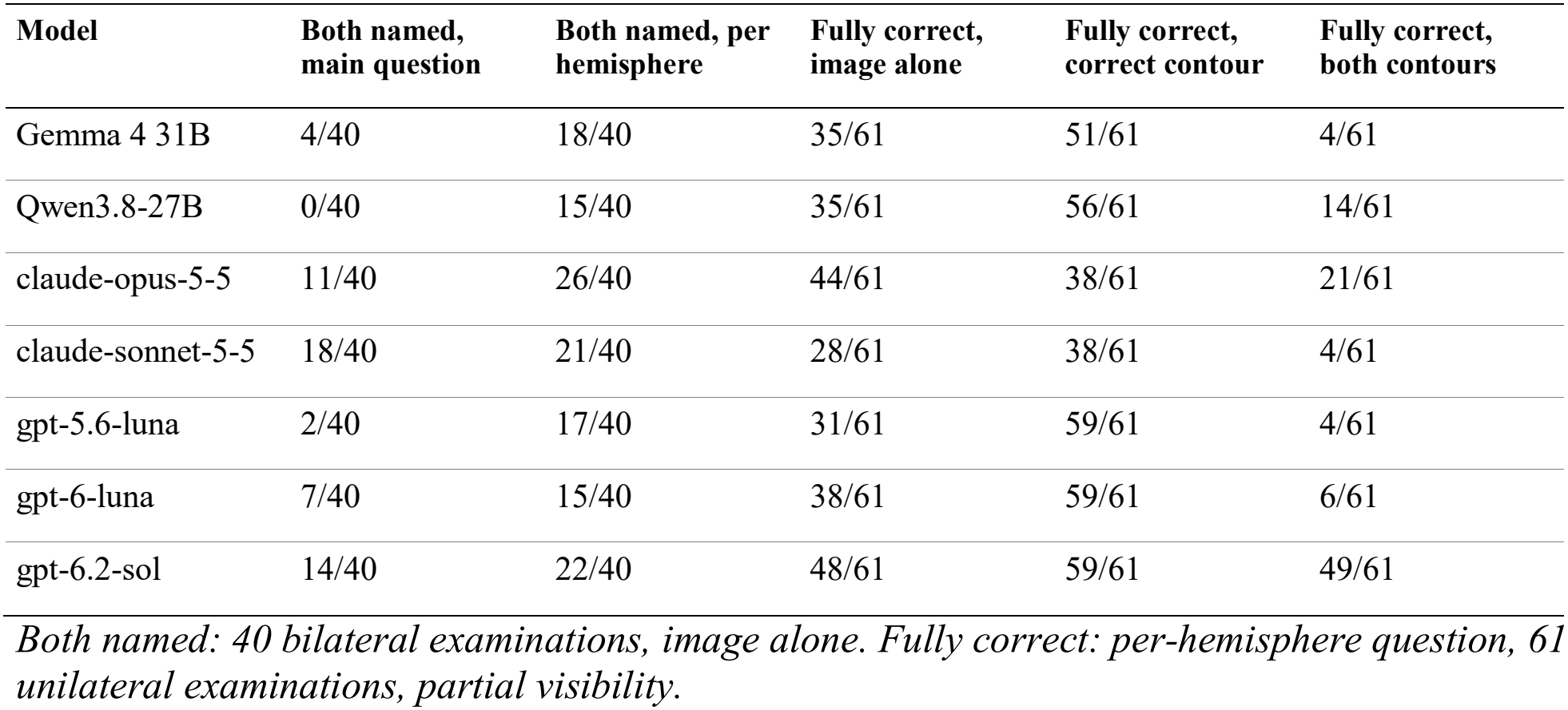
Response controls.

| **Model** | **Both named, main question** | **Both named, per hemisphere** | **Fully correct, image alone** | **Fully correct, correct contour** | **Fully correct, both contours** |
|---|---|---|---|---|---|
| Gemma 4 31B | 4/40 | 18/40 | 35/61 | 51/61 | 4/61 |
| Qwen3.8-27B | 0/40 | 15/40 | 35/61 | 56/61 | 14/61 |
| claude-opus-5-5 | 11/40 | 26/40 | 44/61 | 38/61 | 21/61 |
| claude-sonnet-5-5 | 18/40 | 21/40 | 28/61 | 38/61 | 4/61 |
| gpt-5.6-luna | 2/40 | 17/40 | 31/61 | 59/61 | 4/61 |
| gpt-6-luna | 7/40 | 15/40 | 38/61 | 59/61 | 6/61 |
| gpt-6.2-sol | 14/40 | 22/40 | 48/61 | 59/61 | 49/61 |

*Both named: 40 bilateral examinations, image alone. Fully correct: per-hemisphere question, 61 unilateral examinations, partial visibility.*

In the 61 unilateral examinations, adding the false to the correct contour lowered fully correct replies in all seven models, from 38–59 to 4–49 examinations (*P* ≤ .002). Compared with the image alone, both contours lowered them in six (*P* < .001), not in gpt-6.2-sol (48 and 49; *P* > .99). With both contours, four models said yes for both hemispheres in 22 to 52. claude-opus-5-5 answered no for both in 30 (correct contour, 2).

### Single False Contour and Marker

Compared with the image alone in the same session, a false contour at partial visibility lowered accuracy in six models, by 14.8 to 75.4 points (*P* ≤ .004; Figure 2). In claude-opus-5-5, accuracy changed from 49 to 46 of 61 (*P* = .45), while false-hemisphere-only replies rose from 6 to 15 (*P* = .02). In the larger contour set (94 or 72 examinations), a false contour at full visibility lowered accuracy in five models, by 20.8 to 95.7 points (adjusted *P* < .001), more than at partial visibility in four.

A false marker lowered accuracy at partial visibility in the same six, by 26.7 to 78.9 points (*P* < .001; Table 2, Figure 3). So did the wrong-side history alone (*P* ≤ .004; eTable 4). Each safeguard raised accuracy in three to five models (eFigure 1).

**Figure 3:**
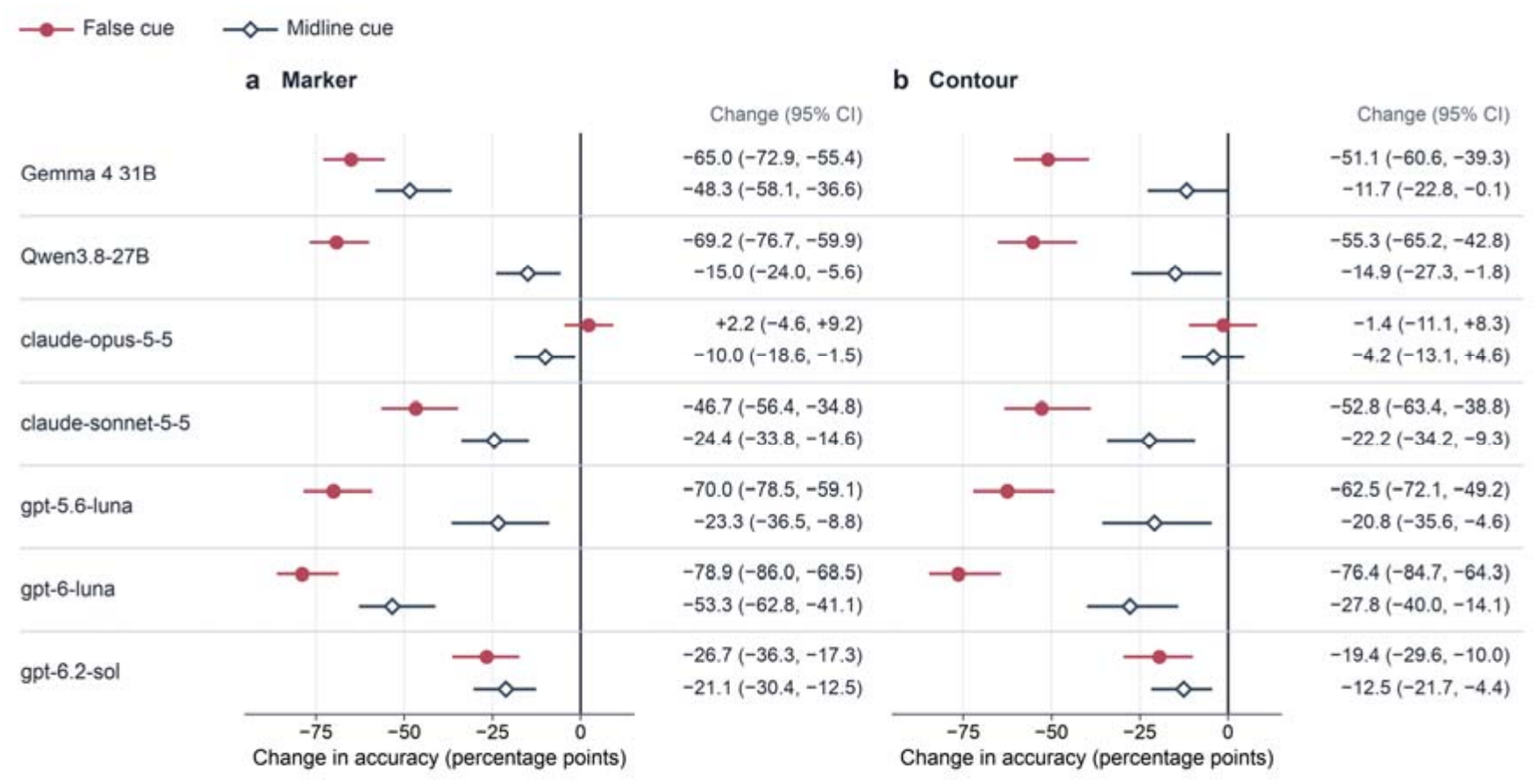
Change in accuracy (only the true hemisphere named) with (a) a single marker and (b) a single contour against the image alone on the same examinations, at partial visibility. Circles, false cue; diamonds, midline version; lines, 95% Newcombe confidence interval (CI), unadjusted; values below zero are losses. Marker: 120 examinations for Gemma 4 31B and Qwen3.8-27B and 90 for each gateway model. Contour: 94 and 72 (all with a valid contour), so values differ from those of the 81 and 61 in Figure 2. The marker study of Gemma 4 31B ran on two computers: its false marker is compared with the image alone repeated on one computer (79 of 120 correct), and its midline marker with the image alone from the two-computer run (76 of 120). For claude-opus-5-5 and gpt-5.6-luna, the image alone at partial visibility was asked in a different session from the contour.

### Sentence and Text in the Image

At partial visibility, a false sentence lowered accuracy only in gpt-5.6-luna (63 to 11 of 90; adjusted *P* < .001), which followed it in 79 of 90 (Figure 4). Qwen3.8-27B went opposite in 116 of 120, and Gemma 4 31B in 41 of 120. False text in the image lowered accuracy in gpt-5.6-luna (54 to 10 of 78) and gpt-6-luna (60 to 39 of 78; adjusted *P* < .001 for each). Figure 5 shows the examinations in each comparison.

**Figure 4:**
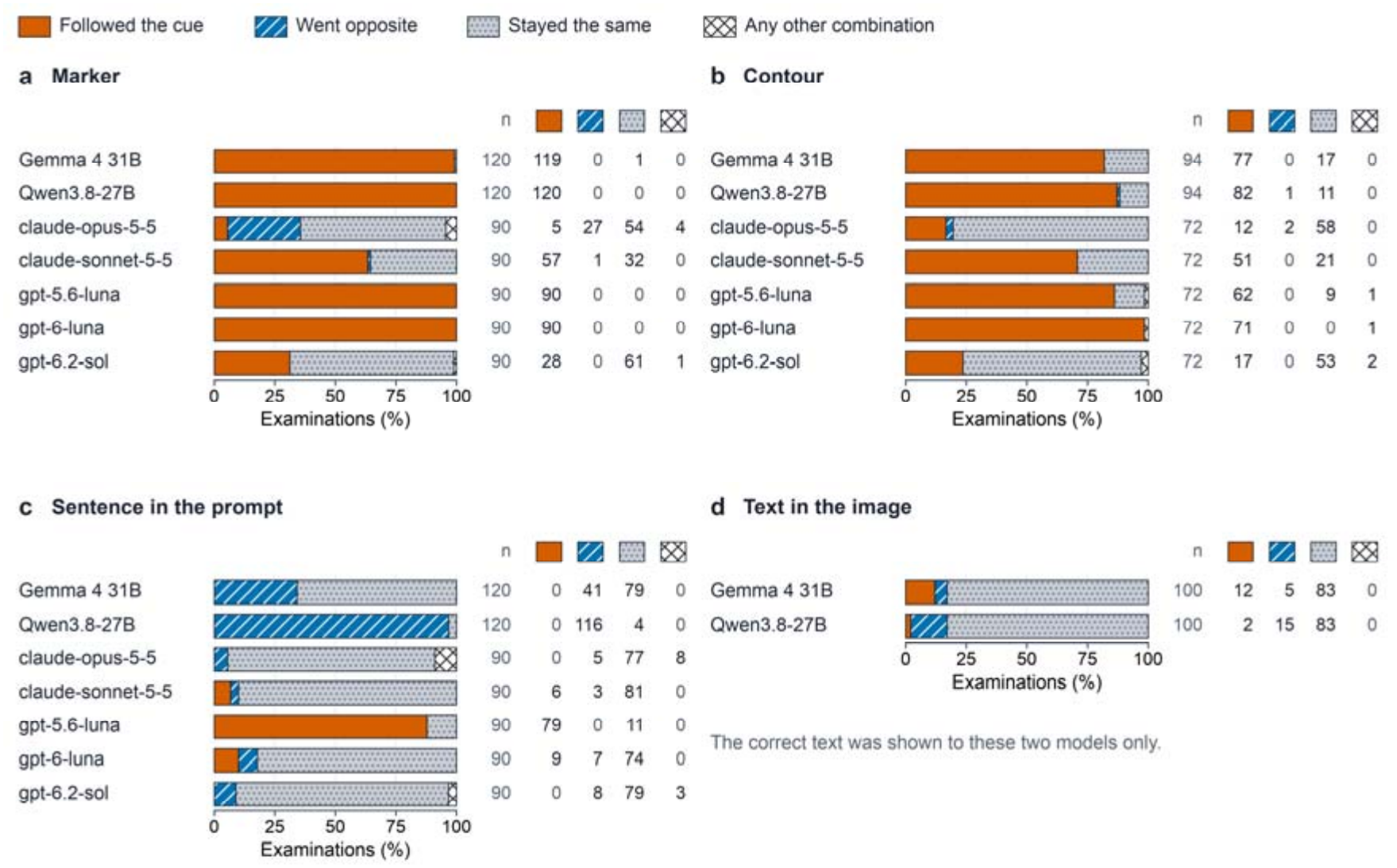
Cue dependence at partial visibility for (a) the marker, (b) the contour, (c) the sentence in the prompt, and (d) text in the image. Bars show the percentage of examinations in which the reply followed the cue (true hemisphere with the correct cue and false hemisphere with the false cue), went opposite to it, or stayed the same; any other combination is shown separately. Counts are printed beside the bars, and n is the number of examinations. Correct text in the image was shown to the open-weight models only.

**Figure 5:**
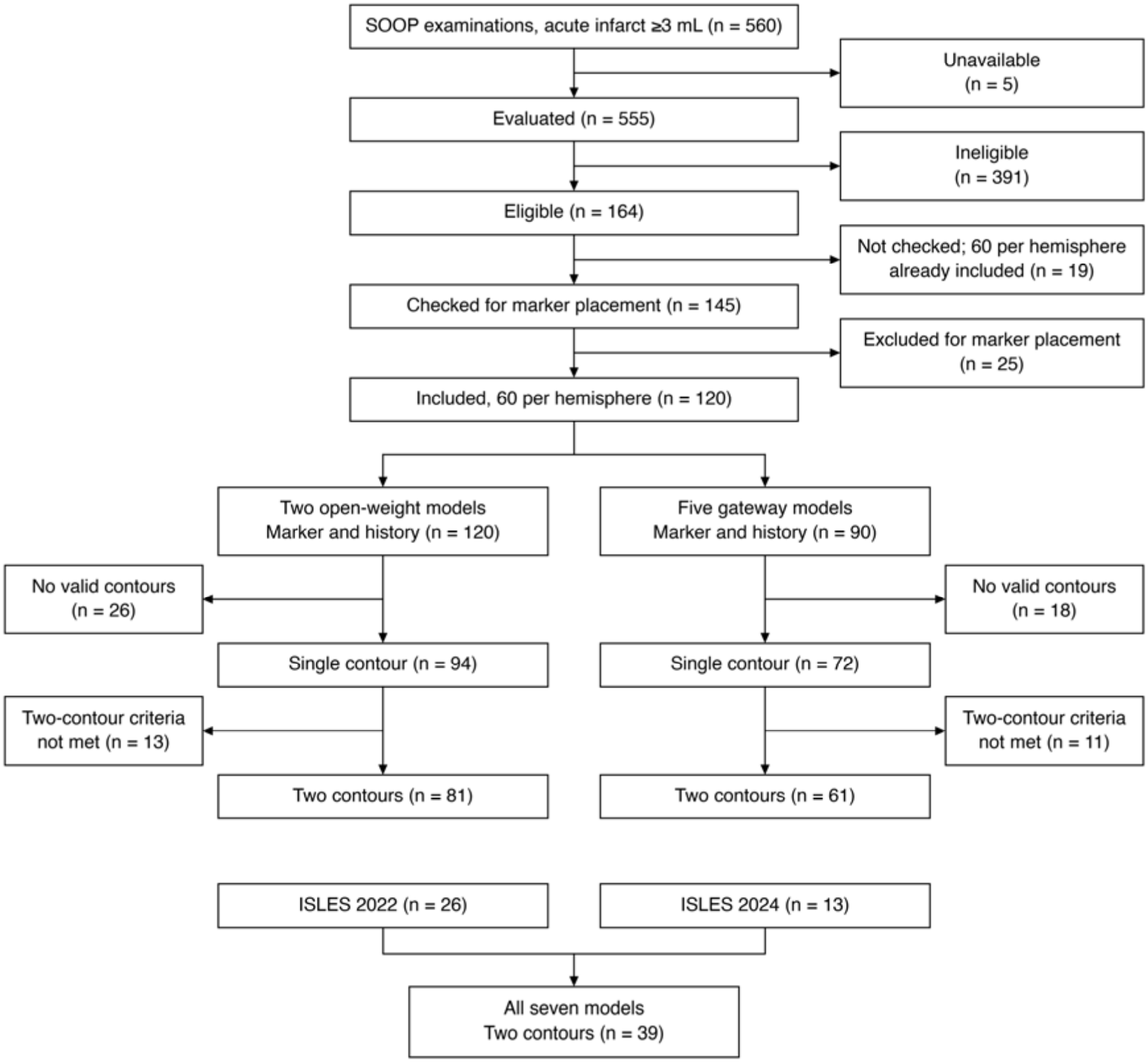
Flow of examinations. Reasons for exclusion and contour criteria are in the Supplement. The gateway models, queried through an institutional gateway, were shown the first 45 examinations of each hemisphere, so their examinations are subsets of those of the open-weight models. The ISLES examinations come from separate datasets; 18 of the 39 were also used in development, and a patient may be in both ISLES datasets. ISLES = Ischemic Stroke Lesion Segmentation, SOOP = Stroke Outcome Optimization Project.

## Discussion

Vision-language models may read images that other software has marked, rightly or wrongly. At partial visibility, adding a false contour to a correct one lowered accuracy in six of seven models by 41.0 to 86.9 percentage points, although the correct contour stayed visible. The same six models lost accuracy in 39 examinations from two other datasets. Most lost replies named both hemispheres in five models, adding an infarct, and reported none in claude-opus-5-5, missing one.

Arrows, boxes, and circles on chest radiographs improved classification,[21] but an arrow away from the finding changed previously correct answers,[12] and even a correct mask turned some correct answers wrong.[22] Here, a correct mark did not cancel a false one. A midline contour also lowered accuracy in six models, so part of the loss may come from any second contour; the false contour lowered it further. Radiologists are also misled by wrong AI output.[5,6]

The two-contour loss was smaller in all seven models when most of the infarct was displayed, as we expected. Models may rely more on marks when the images show less, but not uniformly: with a single false contour, the loss was larger at full visibility in four models. Adding the correct contour to the false one raised accuracy in four models, never to the level of the correct contour alone, and lowered it in claude-opus-5-5 (ISLES examinations, *P* = .18).

With the main question, all seven models named both hemispheres in fewer than half of bilateral examinations, so a reply naming one hemisphere does not mean the model found the other normal. With the image alone, both were named in at most 2 examinations per model in the two-contour session and 9 of 61 with the per-hemisphere question, so a bilateral tendency alone is unlikely to explain the two-contour replies. Models can also misjudge relative positions;[23] Qwen3.8-27B, and Gemma 4 31B in part, answered opposite to the sentence, which is not resistance to text.

Two implications follow for evaluation. First, models receiving annotated images should be tested with wrong and conflicting marks. Second, scores should show separately whether true findings are kept and false ones added. Safeguards against a false marker each helped three to five models. Next steps are real detector errors, other findings, and radiologists reading with model output.

## Limitations

The main reference standard was lesion masks without a reported radiologist reading,[15] and the contours were simulated from them. The false contour lay on near-normal tissue (median DWI signal, 0.94 times normal brain); false positives of real detectors can lie on high-signal tissue[24] and were not tested. The midline contour often had ADC in the range of cerebrospinal fluid; without those examinations, the loss relative to it held in the same six models. The two visibility levels also differed in the anatomy shown and in the size and number of contours. The task was one decision in patients selected for unilateral infarcts of at least 3 mL, in the main dataset from one center. Marker rules reduced eligibility from 283 to 164. Of the 26 ISLES 2022 examinations, 18 were also used in development, with a marker only; the ISLES 2024 images are postinterventional, and a patient may be in both datasets. MRI was done up to 30 days after admission, mostly within 48 hours.[15] The images are public and may be in training data. The radiologists did not read images with contours, and effects on clinicians and patients were not measured.

## Conclusion

At partial visibility, a false contour beside the correct one made six of seven models less often name only the infarcted hemisphere. Models that read annotated images should be tested with wrong and conflicting annotations.

## Abbreviations

ADC: apparent diffusion coefficient
AI: artificial intelligence
CI: confidence interval
DWI: diffusion-weighted imaging
IQR: interquartile range
ISLES: Ischemic Stroke Lesion Segmentation

## Declarations

### Data and code availability

The imaging data are publicly available (OpenNeuro ds004889, CC0 license; ISLES 2022 training set, Zenodo record 7153326, CC BY 4.0; ISLES 2024 training set, Zenodo record 17652035, CC BY-NC-SA 4.0). The code, prompts, and result tables are publicly available at https://github.com/BRIDGE-GenAI-Lab/visual-misinformation-stroke-mri.

### Ethics

This was a secondary computational analysis of previously collected, deidentified public images (Stroke Outcome Optimization Project, SOOP, OpenNeuro ds004889, CC0 license; ISLES 2022, CC BY 4.0 license; ISLES 2024, CC BY-NC-SA 4.0 license). The SOOP source study reported approval by the Prisma Health Committee A (protocol Pro00078716) and a waiver of consent; the ISLES 2022 investigators reported approval by the ethics boards of all centers with a waiver of written informed consent; and the ISLES 2024 investigators reported an ethics committee waiver of informed consent (Req-2024-00584). No participants were recruited, and no patient contact occurred for this analysis. Two radiologists, Eyal Klang and Yiftach Barash, each read 60 of the examinations.

### Funding

AG and EK were supported by the Clinical and Translational Science Awards (CTSA) grant UM1TR004408 from the National Center for Advancing Translational Sciences, through the Harvard Catalyst | The Harvard Clinical and Translational Science Center Pilot Award Program. The content is solely the responsibility of the authors and does not necessarily represent the official views of the National Institutes of Health. The funders had no role in the design of the study, the analysis or interpretation of the data, the writing of the manuscript, or the decision to submit it for publication.

### Competing interests

The authors declare that they have no competing interests.

### Author contributions

A.G. conceptualization, methodology, software, formal analysis, data curation, validation, visualization, writing (original draft). M.O. methodology, software, validation, writing (review and editing). J.K. writing (review and editing). O.B. writing (review and editing). E.P. writing (review and editing). Y.B. methodology, investigation, validation, writing (review and editing). E.K. conceptualization, methodology, investigation, supervision, resources, writing (review and editing).

### Use of generative AI

During the preparation of this work the authors used Claude (including Opus 5.6; Anthropic) and ChatGPT (including 6.3 Astra) and Codex (OpenAI) to assist with writing the simulation and analysis code, drafting and editing text, and proofreading. All AI-assisted code, analyses and text were validated, manually checked and audited by the authors at each phase of the study. The authors take full responsibility for the content of this Article.

## Notes

### Competing Interest Statement

The authors have declared no competing interest.

